# Disparities in Oropharyngeal Squamous Cell Carcinoma Incidence and Mortality Trends by Sex and Appalachian Status

**DOI:** 10.64898/2026.12.16.26370682

**Authors:** Maisha Maliha Rahman, Meredith S. Duncan, Bin Huang, Matthew L. Bush, Erin N. Haynes, Krystle A. Lang Kuhs, Todd Burus

## Abstract

**Purpose:** Incidence and mortality of human papillomavirus (HPV)-associated oropharyngeal squamous cell carcinoma (OPSCC) have increased rapidly in the United States, particularly among males and older adults. This study’s goal was to evaluate disparities in HPV-associated OPSCC incidence and incidence-based mortality (IBM) by Appalachian status, sex, age, and stage at diagnosis.

**Methods:** We performed a population-based analysis using the United States Cancer Statistics dataset for incidence and the Surveillance, Epidemiology, and End Results program for IBM from 2005 to 2022. Disparities by Appalachian status were assessed using rate ratios (RR) and temporal trends were evaluated using Joinpoint regression.

**Results:** Overall incidence and IBM were significantly higher in Appalachia than non-Appalachia for both sexes. Incidence increased significantly among males aged ≥60 years, rising more steeply in Appalachia (average annual percent change, AAPC: 4.09%) than non-Appalachia (AAPC: 3.51%; pairwise p<0.001). IBM among Appalachian males continued to increase significantly (AAPC: 1.51%; p=0.005), concentrated among older males (AAPC: 2.87%; p=0.001). Although incidence rates have stabilized in recent years, stage-specific rates remained persistently higher in Appalachia across all stages. Among females, incidence increased significantly in Appalachia (AAPC: 1.50%; p=0.006) but not in non-Appalachia (AAPC: 0.19%; p=0.110).

**Conclusions:** HPV-associated OPSCC incidence and IBM remain persistently higher in Appalachia, with faster increases among older Appalachian males and among Appalachian females. These findings suggest that national progress has not translated equally across geographic regions and may inform the need for accessible early identification strategies in resource-limited settings.

## INTRODUCTION

Since the 1970s, the incidence and mortality of oropharyngeal squamous cell carcinoma (OPSCC) have increased rapidly in the United States [1]. This increase is being driven by the subset of OPSCCs caused by human papillomavirus (HPV), while OPSCCs caused by tobacco and alcohol are declining [2,3]. OPSCC incidence and mortality increases have been observed primarily in males and older adults [1,4–7]. HPV-associated OPSCC has now surpassed cervical cancer as the most common HPV-associated cancer in the US [3].

Recent national trend analyses suggest the rapid rise in HPV-associated OPSCC incidence may be stabilizing, particularly among younger cohorts [8]. However, the rise is projected to shift toward older adults, a population expected to grow substantially over the coming decades [8,9]. Whether this stabilization reflects broad population-level progress or obscures persistent increases in specific subgroups remains an open question, particularly in regions where barriers to timely diagnosis and specialty care may delay detection and worsen outcomes.

One such region of concern is Appalachia. The Appalachian region, as defined by the Appalachian Regional Commission (ARC), comprises 423 counties across 13 states, extending from southern New York to northern Mississippi, and includes a population of about 26.8 million residents [10]. Substantial geographic disparity in cancer rates exists in the US, with the Appalachian region typically having higher rates for many cancers than in non-Appalachia [11,12]. A recent population-based analysis has also reported higher incidence of HPV-associated cancers among Appalachian residents, including site-specific disparities for oropharyngeal cancers [13]. However, detailed evaluations of HPV-associated OPSCC incidence and incidence-based mortality (IBM) comparing Appalachian and non-Appalachian populations remain limited, particularly across subgroups defined by age and stage at diagnosis. Without this information, it is difficult to determine whether national trends obscure disproportionate increases in populations that may face barriers to timely diagnosis and specialty care, limiting the ability to identify where prevention and earlier identification efforts may be most needed. In this study, we address this gap by analyzing population-based registry data to characterize incidence and IBM patterns of HPV-associated OPSCC across Appalachia and non-Appalachia and extend prior population-based analyses by incorporating data from 2005 to 2022.

## MATERIALS AND METHODS

We conducted a cross-sectional study using the United States Cancer Statistics (USCS) dataset to evaluate incidence and the Surveillance, Epidemiology, and End Results (SEER-21) IBM dataset to evaluate mortality among patients with HPV-associated OPSCC [14,15]. USCS combines data from the Centers for Disease Control and Prevention’s National Program of Cancer Registries and the National Cancer Institute’s SEER Program, providing population-based cancer incidence coverage for the entire US population. Although the National Center for Health Statistics provides data on oropharyngeal cancer mortality from death certificates, there is no information on OPSCC mortality due to the absence of information regarding tumor histology. Because IBM counts deaths among people diagnosed with the cancer, we used IBM to examine mortality associated with OPSCC [16].

We defined HPV-associated OPSCC cases using the following *International Classification of Diseases for Oncology*, Third Edition (ICD-O-3) site codes: C01.9, C02.4, C02.8, C05.1, C05.2, C09.0-C09.1, C09.8-C09.9, C10.0-C10.4, C10.8-C10.9, C14.0, C14.2, or C14.8 [17]. Additionally, we defined invasive squamous cell cases using ICD-O-3 histology codes 8050-8086 and 8120-8131 and restricted to microscopically confirmed cases. This study included HPV-associated OPSCC cases diagnosed between 2005 and 2022, corresponding to the years with complete staging data available across all sub-categories. Cases identified only through death certificates or autopsy reports were excluded (0.02% of cases) due to the absence of histologic data.

We calculated incidence and IBM rates by Appalachian residence at time of diagnosis, with additional stratifications by age group (<60 vs. ≥60 years) and stage (localized, regional, and distant). Age was dichotomized at 60 years, consistent with prior work describing the initial rise in HPV-associated oropharyngeal cancer incidence among individuals younger than 60 years [8,18]. Cases with unknown stage were excluded from stage-specific analyses. Because SEER-21 only includes 46% of the US population, analyses were limited to Appalachian counties in Georgia, Kentucky, and New York for IBM. Rates were age-adjusted to the 2000 US standard population and expressed per 100,000 persons. We reported sex-specific rates in all cases due to consistently higher incidence among males compared to females. SEER*Stat version 9.0.43.0 was used for the analysis [19].

Rate ratios (RRs) were utilized to assess the differences in incidence and IBM rates between regions. We fit annual rates with piecewise log-linear trends using Joinpoint software version 5.4.0, with a maximum of 5 joinpoint, and selecting the number of joinpoints by weighted Bayesian Information Criterion [20]. We extracted estimates for annual percentage changes (APCs) and average APCs (AAPCs) for categories with sufficient annual cases (≥16 for incidence and ≥10 for IBM) [21,22]. Cases from 2020 were excluded from Joinpoint model fitting due to documented interruptions associated with the COVID-19 pandemic [23]. APC quantifies the average yearly change in rates within each trend segment, while AAPC summarizes the overall trend across the entire study period. We used Joinpoint’s pairwise comparison to compare trends between Appalachian and non-Appalachian groups within each stratum, which tests whether two trends are parallel using a permutation procedure, and report the test of parallelism as the pairwise p-value. Statistical significance was defined as 95% confidence intervals (CIs) excluding 1 for RR estimates and 0 for APC and AAPC estimates, and as p-values <0.05 for pairwise trend comparisons.

## RESULTS

### Differences in Incidence by Appalachian Status

A total of 333,198 newly diagnosed HPV-associated OPSCC cases were included in this study, with 32,392 (9.72%) among residents of Appalachia **(Table 1)**. In both regions, most cases were diagnosed among males (Appalachia: 26,285 [81.15%]; non-Appalachia: 246,067 [81.80%]) and at a regional stage (Appalachia: 22,332 [70.82%]; non-Appalachia: 205,299 [71.25%]).

**Table 1:** Incidence of HPV-Associated Oropharyngeal Squamous Cell Carcinoma by Sex, Age and Stage at Diagnosis in Appalachian and Non-Appalachian Regions.

|  | **Non-Appalachia** |  | **Appalachia** |  | **RR (95% CI)** | **p-value** |
| **Characteristic** | **Cases, N (%)** | **Incidence Rate<br>(95% CI)** | **Cases, N (%)** | **Incidence Rate<br>(95% CI)** |  |  |
|---|---|---|---|---|---|---|
| **Overall** | 300,806 (90.28%) | 4.85 (4.83, 4.87) | 32,392 (9.72%) | 5.39 (5.33, 5.45) | 1.11 (1.09, 1.12) | <0.001 |
| Males | 246,067 (81.80%) | 8.34 (8.31, 8.38) | 26,285 (81.15%) | 9.12 (9.01, 9.24) | 1.09 (1.08, 1.11) | <0.001 |
| Females | 54,739 (18.20%) | 1.70 (1.68, 1.71) | 6,107 (18.85%) | 1.96 (1.91, 2.01) | 1.15 (1.12, 1.18) | <0.001 |
| **Males** |  |  |  |  |  |  |
| Age |  |  |  |  |  |  |
| <60 | 106,037 (43.09%) | 4.38 (4.35, 4.40) | 11,821 (44.97%) | 5.30 (5.20, 5.40) | 1.21 (1.19, 1.24) | <0.001 |
| ≥60 | 140,030 (56.91%) | 28.39 (28.24, 28.55) | 14,464 (55.03%) | 28.44 (27.97, 28.92) | 1.00 (0.98, 1.02) | 0.859 |
| Stage |  |  |  |  |  |  |
| Localized | 30,124 (12.75%) | 1.04 (1.03, 1.05) | 3,380 (13.20%) | 1.19 (1.14, 1.23) | 1.14 (1.10, 1.18) | <0.001 |
| Regional | 171,833 (72.73%) | 5.80 (5.77, 5.83) | 18,465 (72.12%) | 6.39 (6.29, 6.48) | 1.10 (1.08, 1.12) | <0.001 |
| Distant | 34,309 (14.52%) | 1.16 (1.15, 1.17) | 3,758 (14.68%) | 1.31 (1.27, 1.35) | 1.13 (1.09, 1.17) | <0.001 |
| **Females** |  |  |  |  |  |  |
| Age |  |  |  |  |  |  |
| <60 | 20,766 (37.94%) | 0.84 (0.83, 0.86) | 2,428 (39.76%) | 1.08 (1.04, 1.13) | 1.28 (1.23, 1.34) | <0.001 |
| ≥60 | 33,973 (62.06%) | 6.00 (5.94, 6.06) | 3,679 (60.24%) | 6.36 (6.16, 6.57) | 1.06 (1.02, 1.10) | 0.001 |
| Stage |  |  |  |  |  |  |
| Localized | 11,086 (21.37%) | 0.34 (0.34, 0.35) | 1,267 (21.37%) | 0.40 (0.38, 0.42) | 1.16 (1.09, 1.24) | <0.001 |
| Regional | 33,466 (64.51%) | 1.04 (1.03, 1.05) | 3,867 (65.22%) | 1.25 (1.21, 1.29) | 1.20 (1.16, 1.24) | <0.001 |
| Distant | 7,327 (14.12%) | 0.23 (0.22, 0.23) | 795 (13.41%) | 0.25 (0.24, 0.27) | 1.12 (1.04, 1.21) | 0.004 |

RR = Rate Ratio; CI = Confidence Interval
Rates are per 100,000, age-adjusted to the 2000 US standard population.
Sex percentages use the region total. Age and stage percentages are within sex; stage percentages exclude cases with unknown stage.

For both males and females, incidence rates were significantly higher in Appalachia compared to non-Appalachia **(Table 1)**. Overall, among males, incidence was 9% higher in Appalachia (RR: 1.09; 95% CI: 1.08 to 1.11; p<0.001), while among females, it was 15% higher (RR: 1.15; 95% CI: 1.12 to 1.18; p<0.001). The geographic gap was more pronounced among younger populations. Among males aged <60 years, incidence in Appalachia was 21% higher (RR: 1.21, 95% CI: 1.19 to 1.24, p<0.001), whereas no significant difference was observed among those aged ≥60 years. A different pattern was observed among females: incidence rates were significantly higher in Appalachia for both age groups, although the disparity was greater among those aged <60 years (RR: 1.28, 95% CI: 1.23 to 1.34, p<0.001) than among those aged ≥60 years (RR: 1.06, 95% CI: 1.02 to 1.10, p=0.001). Stage-specific incidence rates were also higher in Appalachia compared to non-Appalachia. Among males, incidence was 14% higher for localized disease (RR: 1.14, 95% CI: 1.10 to 1.18, p<0.001), 10% higher for regional disease (RR: 1.10, 95% CI: 1.08 to 1.12, p<0.001), and 13% higher for distant disease (RR: 1.13, 95% CI: 1.09 to 1.17, p<0.001). Among females, incidence was 16% higher for localized disease (RR: 1.16, 95% CI: 1.09 to 1.24, p<0.001), 20% higher for regional disease (RR: 1.20, 95% CI: 1.16 to 1.24, p<0.001), and 12% higher for distant disease (RR: 1.12, 95% CI: 1.04 to 1.21, p=0.004).

### Incidence Trends

Overall, incidence among males increased significantly in both non-Appalachia (AAPC: 2.12%; 95% CI: 1.84% to 2.55%, p<0.001) and Appalachia (AAPC: 2.48%; 95% CI: 1.98% to 3.03%, p<0.001), with a more pronounced increase in Appalachia (pairwise p=0.006) **(Supplemental Table 1, Figure 1A).** Recent overall trends suggest stabilization across both regions, with most stage-specific trend showing no significant increase in the most recent segment **(Figure 1A**, **Figure 3A)**. Among males aged ≥60 years, incidence increased significantly overall in both regions but rose more steeply in Appalachia (AAPC: 4.09%; 95% CI: 3.55% to 4.80%, p<0.001) than non-Appalachia (AAPC: 3.51%; 95% CI: 3.30% to 3.76%, p<0.001) (pairwise p<0.001) **(Figure 2A)**. In contrast, no significant overall change was observed among males aged <60 years in either region.

**Figure 1:**
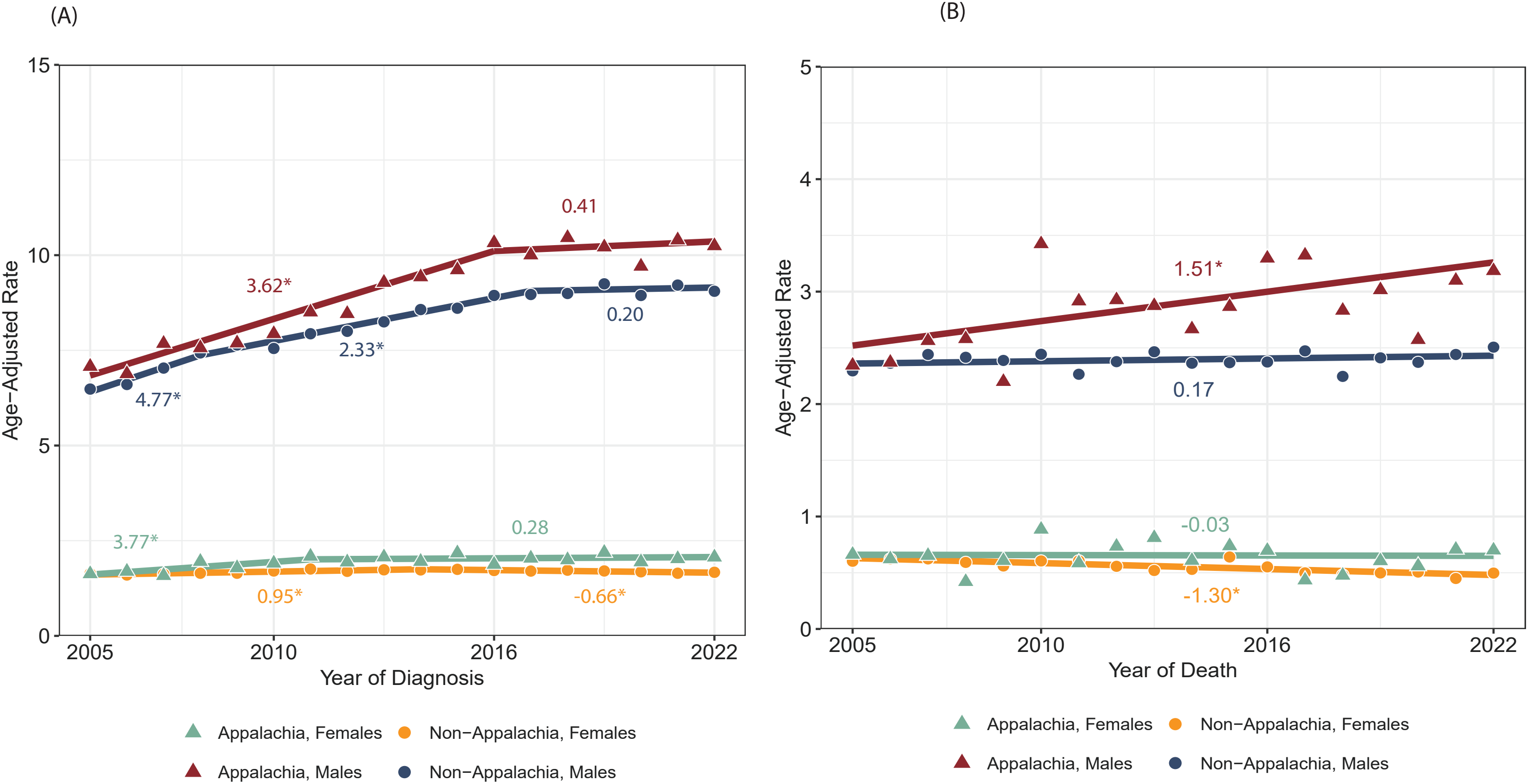
Trends in HPV-associated OPSCC (A) incidence and (B) incidence-based mortality by sex and Appalachian status, 2005-2022. Points show observed annual rates per 100,000, age-adjusted to the 2000 US standard population, and lines show Joinpoint-fitted trends. Labels give the annual percent change (APC, %) for each segment; * p<0.05. Rates for 2020 are shown but were excluded from model fitting. Incidence data are from U.S. Cancer Statistics (year of diagnosis). IBM data are from SEER-21 registries (year of death).

**Figure 2:**
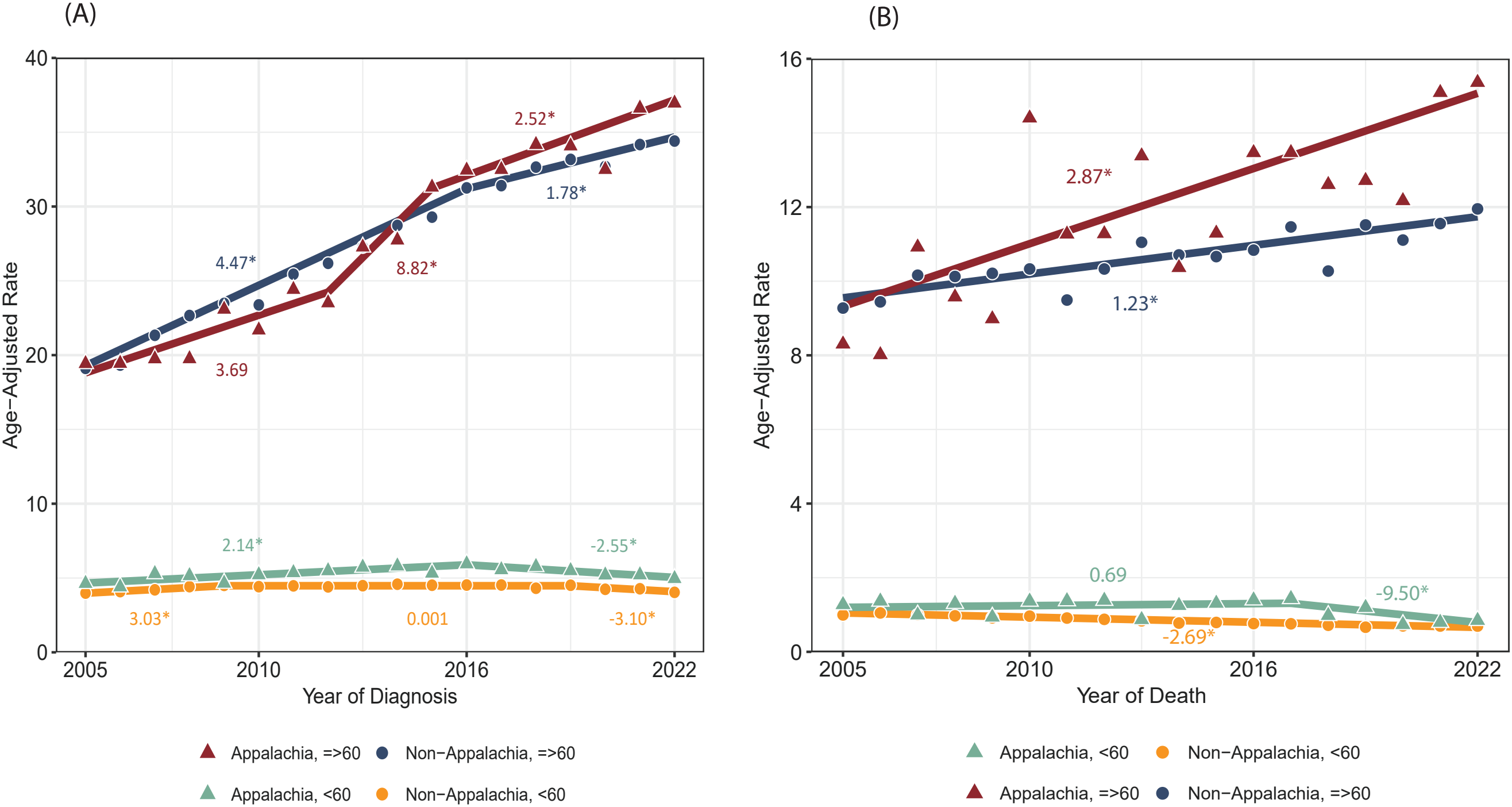
Trends in HPV-associated OPSCC (A) incidence and (B) incidence-based mortality among males by age group (<60 and ≥60 years) and Appalachian status, 2005–2022. Points show observed annual rates per 100,000, age-adjusted to the 2000 US standard population, and lines show Joinpoint-fitted trends. Labels give the annual percent change (APC, %) for each segment; * p<0.05. Rates for 2020 are shown but were excluded from model fitting. Incidence data are from U.S. Cancer Statistics (year of diagnosis). IBM data are from SEER-21 registries (year of death).

**Figure 3:**
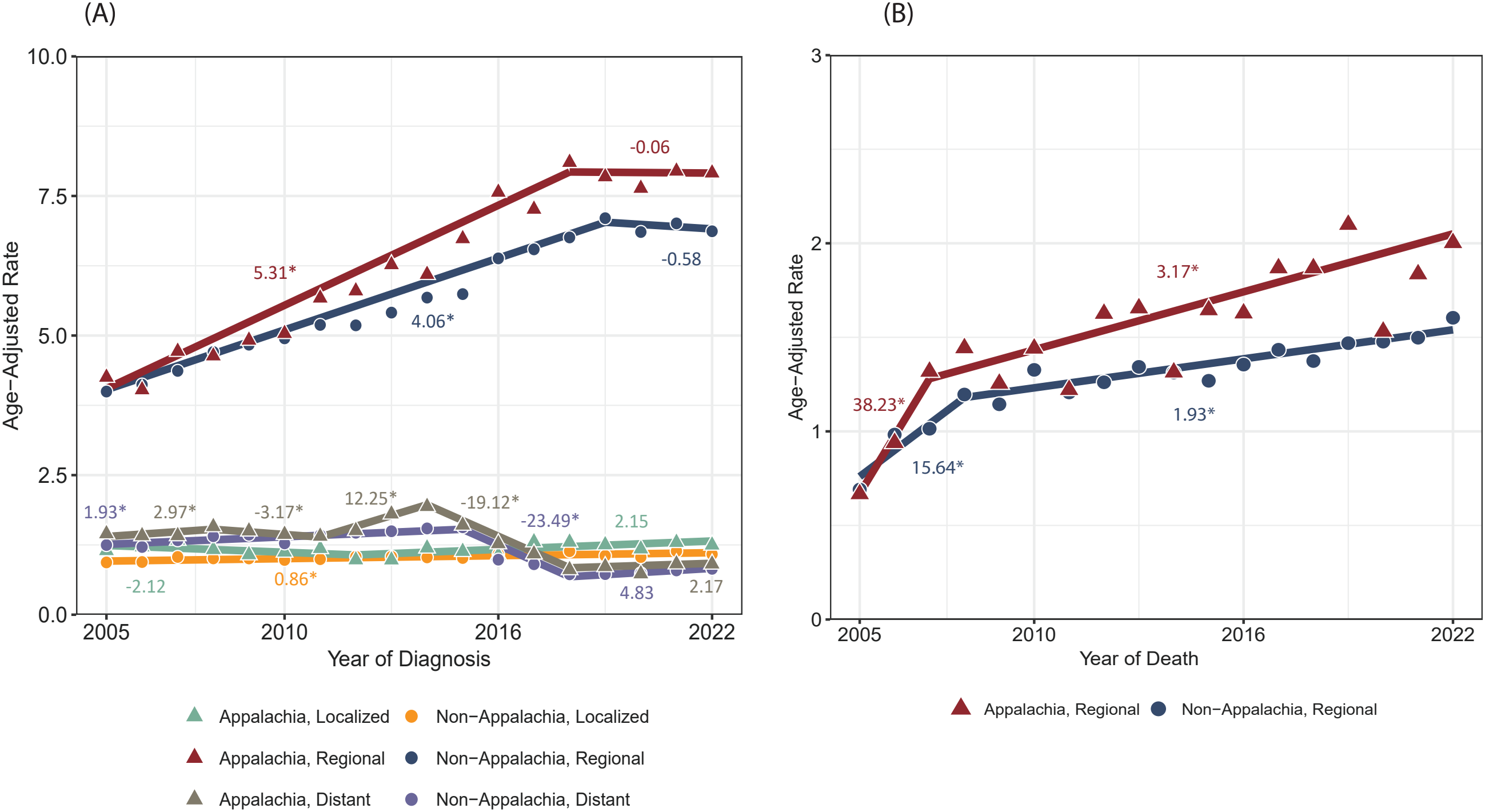
Trends in HPV-associated OPSCC among males by stage at diagnosis and Appalachian status, 2005–2022: (A) incidence by stage and (B) regional-stage incidence-based mortality. Points show observed annual rates per 100,000, age-adjusted to the 2000 US standard population, and lines show Joinpoint-fitted trends. Labels give the annual percent change (APC, %) for each segment; * p<0.05. Rates for 2020 are shown but were excluded from model fitting. Incidence data are from U.S. Cancer Statistics (year of diagnosis). IBM data are from SEER-21 registries (year of death).

Among females, incidence increased significantly overall in Appalachia (AAPC: 1.50%; 95% CI: 0.52% to 2.77%; p=0.006), but not in non-Appalachia (AAPC: 0.19%; 95% CI: -0.07% to 0.47%; p=0.110) **(Supplemental Table 2, Figure 1A)**. This increase was concentrated among females aged ≥60 years, with a steeper rise in Appalachia than non-Appalachia (pairwise p<0.001) **(Supplemental Figure 1, Supplemental Table 2)**. In recent trends, regional-stage incidence stabilized in non-Appalachia (APC: -0.95%; 95% CI: -2.77% to 1.30%; p=0.472) but continued to increase significantly in Appalachia (APC: 2.59%; 95% CI: 1.64% to 3.70%; p<0.001) **(Supplemental Table 2, Supplemental Figure 2)**.

### Differences in Incidence-Based Mortality by Appalachian Status

A total of 36,013 deaths were linked to HPV-associated OPSCC incident cases in the IBM dataset, of which 1,841 (5.11%) occurred among Appalachian residents **(Table 2)**. Similar to incidence, a majority of the IBM deaths were among males (Appalachia: 1,477 [80.23%]; non-Appalachia: 27,008 [79.04%]) and among individuals diagnosed at regional stage (Appalachia: 994 [57.59%]; non-Appalachia: 18,389 [59.28%]).

**Table 2:**
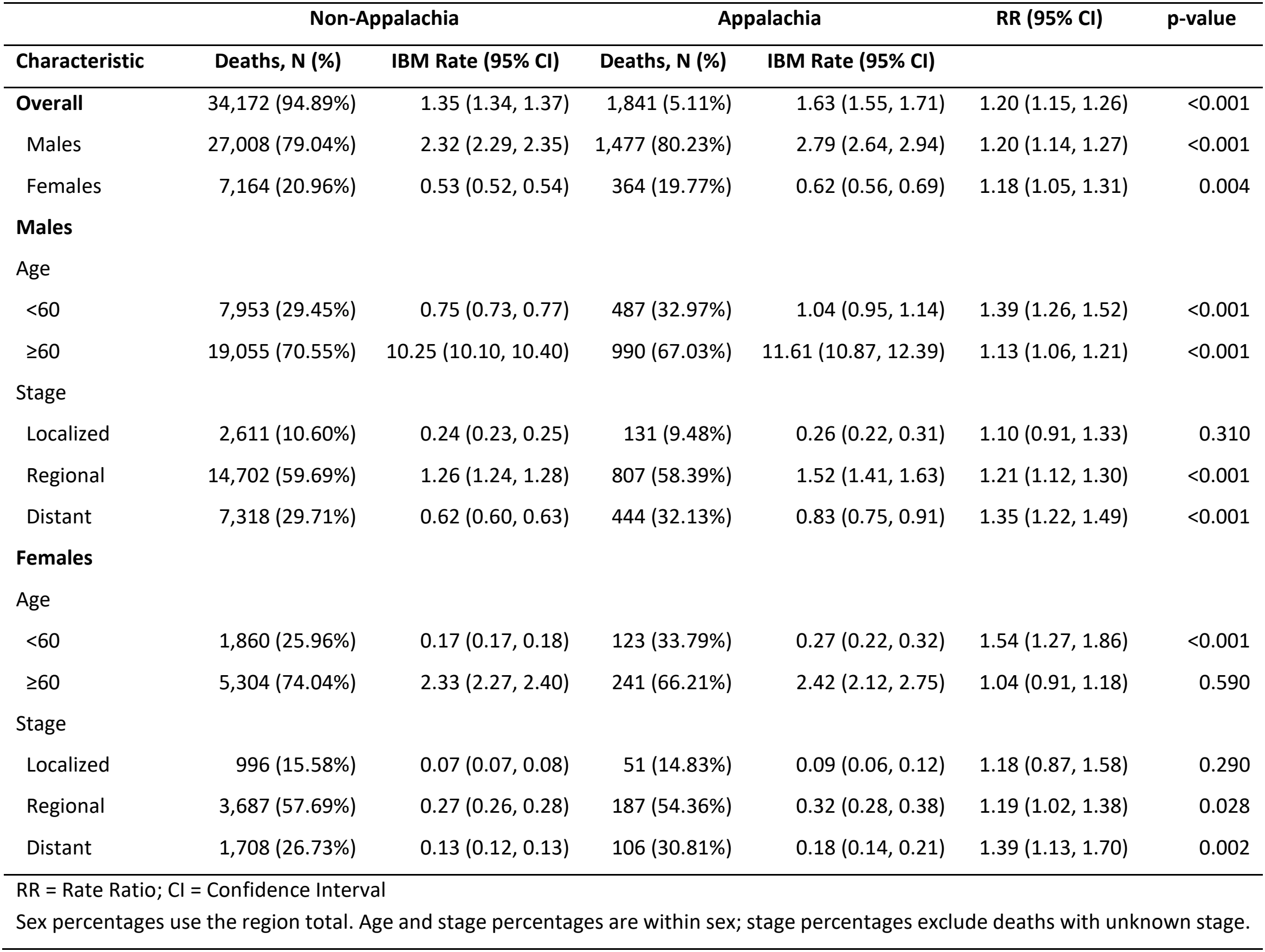
Incidence-Based Mortality of HPV-Associated Oropharyngeal Squamous Cell Carcinoma by Sex, Age, and Stage at Diagnosis in Appalachian and Non-Appalachian Regions.

|  | **Non-Appalachia** |  | **Appalachia** |  | **RR (95% CI)** | **p-value** |
| **Characteristic** | **Deaths, N (%)** | **IBM Rate (95% CI)** | **Deaths, N (%)** | **IBM Rate (95% CI)** |  |  |
|---|---|---|---|---|---|---|
| **Overall** | 34,172 (94.89%) | 1.35 (1.34, 1.37) | 1,841 (5.11%) | 1.63 (1.55, 1.71) | 1.20 (1.15, 1.26) | <0.001 |
| Males | 27,008 (79.04%) | 2.32 (2.29, 2.35) | 1,477 (80.23%) | 2.79 (2.64, 2.94) | 1.20 (1.14, 1.27) | <0.001 |
| Females | 7,164 (20.96%) | 0.53 (0.52, 0.54) | 364 (19.77%) | 0.62 (0.56, 0.69) | 1.18 (1.05, 1.31) | 0.004 |
| **Males** |  |  |  |  |  |  |
| Age |  |  |  |  |  |  |
| <60 | 7,953 (29.45%) | 0.75 (0.73, 0.77) | 487 (32.97%) | 1.04 (0.95, 1.14) | 1.39 (1.26, 1.52) | <0.001 |
| ≥60 | 19,055 (70.55%) | 10.25 (10.10, 10.40) | 990 (67.03%) | 11.61 (10.87, 12.39) | 1.13 (1.06, 1.21) | <0.001 |
| Stage |  |  |  |  |  |  |
| Localized | 2,611 (10.60%) | 0.24 (0.23, 0.25) | 131 (9.48%) | 0.26 (0.22, 0.31) | 1.10 (0.91, 1.33) | 0.310 |
| Regional | 14,702 (59.69%) | 1.26 (1.24, 1.28) | 807 (58.39%) | 1.52 (1.41, 1.63) | 1.21 (1.12, 1.30) | <0.001 |
| Distant | 7,318 (29.71%) | 0.62 (0.60, 0.63) | 444 (32.13%) | 0.83 (0.75, 0.91) | 1.35 (1.22, 1.49) | <0.001 |
| **Females** |  |  |  |  |  |  |
| Age |  |  |  |  |  |  |
| <60 | 1,860 (25.96%) | 0.17 (0.17, 0.18) | 123 (33.79%) | 0.27 (0.22, 0.32) | 1.54 (1.27, 1.86) | <0.001 |
| ≥60 | 5,304 (74.04%) | 2.33 (2.27, 2.40) | 241 (66.21%) | 2.42 (2.12, 2.75) | 1.04 (0.91, 1.18) | 0.590 |
| Stage |  |  |  |  |  |  |
| Localized | 996 (15.58%) | 0.07 (0.07, 0.08) | 51 (14.83%) | 0.09 (0.06, 0.12) | 1.18 (0.87, 1.58) | 0.290 |
| Regional | 3,687 (57.69%) | 0.27 (0.26, 0.28) | 187 (54.36%) | 0.32 (0.28, 0.38) | 1.19 (1.02, 1.38) | 0.028 |
| Distant | 1,708 (26.73%) | 0.13 (0.12, 0.13) | 106 (30.81%) | 0.18 (0.14, 0.21) | 1.39 (1.13, 1.70) | 0.002 |

RR = Rate Ratio; CI = Confidence Interval
Sex percentages use the region total. Age and stage percentages are within sex; stage percentages exclude deaths with unknown stage.

IBM was significantly higher in Appalachia overall for both sexes **(Table 2)**. IBM was 20% higher among Appalachian males compared to non-Appalachian males (RR: 1.20, 95% CI: 1.14 to 1.27, p<0.001), and 18% higher among Appalachian females compared to non-Appalachian females (RR: 1.18, 95% CI: 1.05 to 1.31, p=0.004). Similar to incidence, differences in IBM were more pronounced among younger populations. Among individuals aged <60 years, IBM rates were 39% higher among Appalachian males (RR: 1.39; 95% CI: 1.26–1.52; p<0.001) and 54% higher among Appalachian females (RR: 1.54; 95% CI: 1.27–1.86; p<0.001) compared with non-Appalachian individuals. IBM rates were significantly higher among Appalachian individuals diagnosed with regional (males: RR: 1.21, 95% CI: 1.12 to 1.30; females: RR: 1.19, 95% CI: 1.02 to 1.38; all p<0.05) and distant disease (males: RR: 1.35, 95% CI: 1.22 to 1.49; females: RR: 1.39, 95% CI: 1.13 to 1.70; all p<0.05). We observed no significant difference between Appalachia and non-Appalachia for local stage IBM rates for males (p=0.310) or females (p=0.290).

### Incidence-Based Mortality Trends

Overall, IBM trends were significantly increasing among Appalachian males (AAPC: 1.51%; 95% CI: 0.58%-2.60%, p=0.005), but not among females **(Figure 1B, Supplemental Table 3)**. While IBM trends declined significantly among males aged <60 years in non-Appalachia and had a non-significant trend in Appalachia, they increased significantly among those aged ≥60 years in both Appalachia (AAPC: 2.87%; 95% CI: 1.47%-4.69%, p=0.001) and non-Appalachia (AAPC: 1.23%; 95% CI: 0.85%-1.64%, p<0.001) **(Figure 2B, Supplemental Table 3)**.

## DISCUSSION

This study provides a comprehensive evaluation of disparities and temporal patterns in HPV-associated OPSCC across Appalachian and non-Appalachian populations from 2005 to 2022. While overall national trends suggest stabilization in younger cohorts, incidence continued to rise among older males, with more pronounced increases in Appalachia. Most stage-specific incidence trends stabilized in recent years, while rates remained higher in Appalachia, suggesting that geographic disparities are entrenched rather than narrowing. Critically, IBM among older Appalachian males continued to rise faster than among non-Appalachian counterparts in SEER-covered regions, suggesting concurrent disparities in incidence and mortality. Implementation considerations are central to interpreting these findings, as resource-limited settings like Appalachia face distinct challenges including travel distance and limited access to specialty care that can impede timely evaluation and referral, particularly for older adults. This suggests the need for targeted and accessible early identification strategies in these settings [24–26].

Prior population-based studies have documented rising HPV-associated OPSCC incidence in the United States, particularly among males [4]. Our analyses extend the literature by demonstrating that these trends are not uniform, with faster increases among older Appalachian males for both incidence and IBM. This pattern aligns with prior national trend analyses showing continued increases among older males, a population known to face persistent barriers to timely and specialty care [8,24,27]. Although incidence rates have plateaued across most stages in recent years, they remain consistently higher in Appalachia, suggesting that stabilization at the national level does not reflect equal progress across geographic regions.

Prior research has shown that treatments for HPV-associated OPSCC are frequently associated with favorable survival outcomes; however, substantial post-treatment morbidity persists due to delayed detection, including reduced quality of life related to depression, pain, speech dysfunction, and dysphagia [28–30]. In our study, IBM rates for local-stage disease did not differ significantly between Appalachian and non-Appalachian males or females, whereas the rates were significantly higher at later stages. In the absence of an established screening approach for HPV-associated OPSCC, progress will likely depend on feasible, scalable strategies that combine prevention with improved pathways to prompt diagnosis. Although HPV vaccination has the potential to prevent HPV-associated cancers in vaccine-eligible cohorts, uptake has been reported to be particularly low in some Appalachian subregions [13,31,32]. Additionally, the birth cohorts now experiencing rising incidence are unlikely to benefit from vaccination, which may make earlier detection particularly relevant for these groups [8].

A key strength of this study is the use of USCS for incidence, which provides a comprehensive assessment of HPV-associated OPSCC incidence by Appalachian status stratified by age and stage at diagnosis and enables identification of subgroups in which disparities and temporal changes were most pronounced. In addition, the use of IBM to evaluate OPSCC-specific mortality allowed deaths to be directly linked to histologically confirmed HPV-associated OPSCC cases. This approach overcomes key limitations of death certificate-based mortality, which lacks tumor histology, and enables mortality trends to be examined in relation to clinical characteristics at diagnosis [16].

Several limitations should be considered when interpreting these findings. First, IBM estimates may not generalize to regions not represented in SEER or to areas with different demographic or healthcare contexts. However, demographic comparisons of SEER-covered areas and the broader Appalachian and US population showed similar distributions across key characteristics including age, sex, race, poverty, and educational attainment **(Supplemental Table 4)**, supporting the use of SEER as a reasonable proxy for the broader population. Second, despite the large overall sample size, small case counts in certain stratified analyses limited the ability to estimate stable rates and trends for some subgroups, and trend analyses were restricted to categories meeting minimum case thresholds. Third, HPV status was inferred using anatomic site and histology, rather than direct HPV biomarker data, which may result in some misclassification of HPV attribution. However, this approach is consistent with prior population-based studies and remains the most feasible method for large-scale registry analyses [33,34]. Finally, SEER lacks detailed information on individual-level risk factors, comorbidities, treatment patterns, and healthcare access, precluding assessment of mechanisms underlying the observed disparities or adjustment for factors that may influence mortality trends. Nevertheless, this analysis incorporates the most recent registry data available, extending through 2022, thereby updating prior studies and capturing recent temporal patterns that may not be reflected in earlier analyses.

In this study, we found that HPV-associated OPSCC incidence and IBM were higher in Appalachia than non-Appalachia, with disparities most pronounced among older males in recent years. While most incidence trends have stabilized in recent years, incidence remains higher in Appalachia across all stages, and IBM among Appalachian males continues to rise while remaining stable among non-Appalachian males. Because earlier diagnosis of OPSCC is associated with improved survival and better post-treatment quality of life, these findings may inform the need for accessible, scalable early-identification strategies that can be implemented in medically underserved settings [30,35,36]. Future research should focus on developing and evaluating population-level approaches to early identification of HPV-associated OPSCC that are feasible in resource-limited settings, to address geographic disparities in outcomes.

## Data Availability

Data used for this study were obtained via a restricted-use agreement with the Centers for Disease Control and Prevention's US Cancer Statistics and Surveillance, Epidemiology, and End Results program. Aggregated and appropriately suppressed data pertaining to this study may be obtained from the study authors upon request.

https://seer.cancer.gov/data-software/documentation/seerstat/

## Author Contributions

Conceptualization: All authors

Data curation: All authors

Formal analysis: MMR

Funding acquisition: N/A

Supervision: KLK

Validation: KLK, TB

Visualization: MMR, TB

Writing (original draft): MMR, KLK, TB

Writing (review & editing): All authors

## Ethics Statement

This study was deemed exempt from review by the University of Kentucky Institutional Review Board.

