## Supplemental Tables and Figure Captions for "Disparities in Oropharyngeal Squamous Cell Carcinoma Incidence and Mortality Trends by Sex and Appalachian Status"

*Supplemental Table 1: Trends in Incidence of HPV-Associated Oropharyngeal Squamous Cell Carcinoma Among Males in Appalachian and Non-Appalachian Regions, 2005–2022*

| | **Incidence Trend among Males** | | | | | |
|---|---|---|---|---|---|---|
| | | | | | **Overall (2005-2022)** | |
| | **Region** | **Year** | **APC (95% CI)** | **p-value** | **AAPC (95% CI)** | **p-value** |
| **Overall** | Non-Appalachia | 2005-2008 | 4.77 (2.88, 9.26) | <0.001 | | |
| | | 2008-2017 | 2.33 (1.51, 2.80) | 0.033 | 2.12 (1.84, 2.55) | <0.001 |
| | | 2017-2022 | 0.20 (-1.19, 1.10) | 0.632 | | |
| | Appalachia | 2005-2016 | 3.62 (3.06, 4.91) | <0.001 | 2.48 (1.98, 3.03) | <0.001 |
| | | 2016-2022 | 0.41 (-1.97, 1.70) | 0.502 | | |
| **Age** | | | | | | |
| <60 | Non-Appalachia | 2005-2009 | 3.03 (1.85, 5.55) | <0.001 | | |
| | | 2009-2019 | 0.001 (-0.32, 0.45) | 0.886 | 0.15 (-0.11, 0.45) | 0.221 |
| | | 2019-2022 | -3.10 (-4.45, -1.49) | <0.001 | | |
| | Appalachia | 2005-2016 | 2.14 (1.36, 3.60) | <0.001 | 0.46 (-0.20, 1.10) | 0.160 |
| | | 2016-2022 | -2.55 (-5.88, -0.69) | 0.009 | | |
| ≥60 | Non-Appalachia | 2005-2016 | 4.47 (4.12, 4.99) | <0.001 | 3.51 (3.30, 3.76) | <0.001 |
| | | 2016-2022 | 1.78 (0.91, 2.43) | 0.002 | | |
| | Appalachia | 2005-2012 | 3.69 (-1.95, 6.24) | 0.128 | | |
| | | 2012-2015 | 8.82 (4.76, 11.51) | 0.016 | 4.09 (3.55, 4.80) | <0.001 |
| | | 2015-2022 | 2.52 (0.68, 3.83) | 0.021 | | |
| **Stage** | | | | | | |
| Localized | Non-Appalachia | 2005-2022 | 0.86 (0.46, 1.32) | 0.001 | 0.86 (0.46, 1.32) | 0.001 |
| | Appalachia | 2005-2012 | -2.12 (-13.41, 14.49) | 0.212 | 0.37 (-0.95, 2.30) | 0.480 |
| | | 2012-2022 | 2.15 (-4.95, 10.07) | 0.096 | | |
| Regional | Non-Appalachia | 2005-2019 | 4.06 (3.81, 4.49) | <0.001 | 3.22 (2.95, 3.52) | <0.001 |
| | | 2019-2022 | -0.58 (-2.16, 1.59) | 0.643 | | |
| | Appalachia | 2005-2018 | 5.31 (4.75, 6.76) | <0.001 | 4.02 (3.36, 4.79) | <0.001 |
| | | 2018-2022 | -0.06 (-4.50, 2.78) | 0.978 | | |
| Distant | Non-Appalachia | 2005-2015 | 1.93 (0.82, 3.38) | <0.001 | | |
| | | 2015-2018 | -23.49 (-27.40, -16.64) | <0.001 | -2.46 (-3.37, -1.72) | <0.001 |
| | | 2018-2022 | 4.83 (-0.19, 15.81) | 0.062 | | |
| | Appalachia | 2005-2008 | 2.97 (0.48, 9.89) | 0.036 | | |
| | | 2008-2011 | -3.17 (-6.04, -0.59) | 0.030 | | |
| | | 2011-2014 | 12.25 (9.30, 15.25) | <0.001 | -2.47 (-3.05, -1.82) | <0.001 |
| | | 2014-2018 | -19.12 (-21.62, -17.40) | <0.001 | | |
| | | 2018-2022 | 2.17 (-0.86, 9.34) | 0.138 | | |

CI = Confidence Interval; APC = annual percent change; AAPC = average annual percent change

*Supplemental Table 2: Trends in Incidence of HPV-Associated Oropharyngeal Squamous Cell Carcinoma Among females in Appalachian and Non-Appalachian Regions, 2005-2022*

| | Incidence Trend among Females | | | | | |
|---|---|---|---|---|---|---|
| | | | | | **Overall (2005-2022)** | |
| | **Region** | **Year** | **APC (95% CI)** | **p-value** | **AAPC (95% CI)** | **p-value** |
| **Overall** | Non-Appalachia | 2005-2014 | 0.95 (0.53, 1.89) | <0.001 | 0.19 (-0.07, 0.47) | 0.110 |
| | | 2014-2022 | -0.66 (-1.60, -0.17) | 0.008 | | |
| | Appalachia | 2005-2011 | 3.77 (1.64, 16.16) | 0.004 | 1.50 (0.52, 2.77) | 0.006 |
| | | 2011-2022 | 0.28 (-3.28, 1.25) | 0.745 | | |
| **Age** | | | | | | |
| <60 | Non-Appalachia | 2005-2015 | 0.83 (-0.13, 1.80) | 0.083 | -0.94 (-1.75, -0.13) | 0.023 |
| | | 2015-2022 | -3.43 (-5.08, -1.74) | 0.001 | | |
| | Appalachia | 2005-2015 | 2.47 (0.68, 4.29) | 0.011 | 0.24 (-1.21, 1.70) | 0.750 |
| | | 2015-2022 | -2.86 (-5.74, 0.10) | 0.057 | | |
| ≥60 | Non-Appalachia | 2005-2022 | 0.87 (0.62, 1.13) | <0.001 | 0.87 (0.62, 1.13) | <0.001 |
| | Appalachia | 2005-2022 | 1.98 (1.15, 2.81) | <0.001 | 1.98 (1.15, 2.81) | <0.001 |
| **Stage** | | | | | | |
| Localized | Non-Appalachia | 2005-2022 | -1.07 (-1.66, -0.45) | <0.001 | -1.07 (-1.66, -0.45) | <0.001 |
| | Appalachia | 2005-2022 | 0.40 (-0.67, 1.57) | 0.374 | 0.40 (-0.67, 1.57) | 0.374 |
| Regional | Non-Appalachia | 2005-2019 | 2.10 (1.86, 3.07) | <0.001 | 1.55 (1.24, 1.98) | <0.001 |
| | | 2019-2022 | -0.95 (-2.77, 1.30) | 0.472 | | |
| | Appalachia | 2005-2022 | 2.59 (1.64, 3.70) | <0.001 | 2.59 (1.64, 3.70) | <0.001 |
| Distant | Non-Appalachia | 2005-2015 | 0.14 (-0.72, 1.22) | 0.677 | | |
| | | 2015-2018 | -23.29 (-26.40, -17.73) | <0.001 | -3.13 (-3.86, -2.50) | <0.001 |
| | | 2018-2022 | 6.17 (2.18, 15.24) | 0.004 | | |
| | Appalachia | 2005-2014 | 4.06 (-16.64, 25.75) | 0.203 | -2.40 (-6.18, 0.59) | 0.105 |
| | | 2014-2017 | -25.22 (-36.45, 24.82) | 0.225 | | |
| | | 2017-2022 | 2.02 (-13.95, 31.02) | 0.628 | | |

CI = Confidence Interval; APC = annual percent change; AAPC = average annual percent change

*Supplemental Table 3: Trends in Incidence-Based Mortality of HPV-Associated Oropharyngeal Squamous Cell Carcinoma Among Males in Appalachian and Non-Appalachian Regions, 2005-2022*

| | **IBM Trend among Males** | | | | | |
|---|---|---|---|---|---|---|
| | | | | | **Overall (2005-2022)** | |
| | **Region** | **Year** | **APC (95% CI)** | **p-value** | **AAPC (95% CI)** | **p-value** |
| **Overall** | Non-Appalachia | 2005-2022 | 0.17 (-0.16, 0.53) | 0.293 | 0.17 (-0.16, 0.53) | 0.293 |
| | Appalachia | 2005-2022 | 1.51 (0.58, 2.60) | 0.005 | 1.51 (0.58, 2.60) | 0.005 |
| **Age** | | | | | | |
| <60 | Non-Appalachia | 2005-2022 | -2.69 (-3.13, -2.28) | <0.001 | -2.69 (-3.13, -2.28) | <0.001 |
| | Appalachia | 2005-2017 | 0.69 (-1.15, 15.34) | 0.374 | -2.42 (-4.68, 0.22) | 0.069 |
| | | 2017-2022 | -9.50 (-21.84, -2.61) | 0.002 | | |
| ≥60 | Non-Appalachia | 2005-2022 | 1.23 (0.85, 1.64) | <0.001 | 1.23 (0.85, 1.64) | <0.001 |
| | Appalachia | 2005-2022 | 2.87 (1.47, 4.69) | 0.001 | 2.87 (1.47, 4.69) | 0.001 |
| **Stage** | | | | | | |
| Localized | Non-Appalachia | 2005-2008 | 31.52 (20.01, 44.42) | <0.001 | 4.50 (3.52, 5.95) | <0.001 |
| | | 2008-2018 | -1.99 (-6.51, -0.97) | 0.018 | | |
| | | 2018-2022 | 3.22 (-0.70, 7.89) | 0.120 | | |
| | Appalachia^ | ~ | ~ | ~ | ~ | ~ |
| Regional | Non-Appalachia | 2005-2008 | 15.64 (7.16, 38.44) | <0.001 | 4.23 (3.35, 5.92) | <0.001 |
| | | 2008-2022 | 1.93 (0.88, 2.68) | 0.012 | | |
| | Appalachia | 2005-2007 | 38.23 (9.17, 73.54) | <0.001 | 6.78 (4.88, 9.59) | <0.001 |
| | | 2007-2022 | 3.17 (1.45, 4.34) | 0.021 | | |
| Distant | Non-Appalachia | 2005-2007 | 19.88 (9.97, 30.70) | <0.001 | 1.23 (0.47, 2.25) | 0.004 |
| | | 2007-2015 | 1.69 (-0.97, 3.14) | 0.078 | | |
| | | 2015-2018 | -8.78 (-11.74, 3.42) | 0.066 | | |
| | | 2018-2022 | -0.32 (-4.21, 4.88) | 0.997 | | |
| | Appalachia^ | ~ | ~ | ~ | ~ | ~ |

CI = Confidence Interval; APC = annual percent change; AAPC = average annual percent change

^ Count lower than 10

~ Could not analyze due to lower counts.

*Supplemental Table 4: Comparison of Demographic Characteristics of Appalachian and Non-Appalachian Populations Overall and Within SEER-Covered Counties, 2018–2022 American Community Survey 5-Year Estimates*

| **Variables** | **Appalachia** | **Appalachia SEER** | **US** | **US SEER** |
| --- | ---: | ---: | ---: | ---: |
| Total Population | 26,064,622 | 5,523,423 | 303,660,859 | 150,807,690 |
| Females | 50.5% | 50.4% | 50.4% | 50.3% |
| Age 65+ | 18.8% | 16.1% | 16.3% | 15.2% |
| Two or More Races, NH | 2.8% | 2.8% | 3.6% | 3.3% |
| Asian, NH | 1.9% | 4.1% | 6.0% | 8.4% |
| Black, NH | 9.7% | 10.2% | 12.3% | 11.3% |
| Hispanic (Any Race) | 5.6% | 10.0% | 19.8% | 26.9% |
| Other Races, NH | 0.5% | 0.5% | 1.2% | 1.0% |
| White, NH | 79.5% | 72.3% | 57.1% | 49.0% |
| Living in poverty | 14.3% | 14.2% | 12.4% | 12.6% |
| College graduates | 26.7% | 27.4% | 35.0% | 36.1% |

NH = Non-Hispanic
SEER = Surveillance, Epidemiology, and End Results

**Supplemental Figure 1: Trends in HPV-associated OPSCC incidence among females by age group (<60 and ≥60 years) and Appalachian status, 2005–2022.**

Points show observed annual age-adjusted rates per 100,000 (2000 US standard population), and lines show Joinpoint-fitted trends. Labels give APCs (%); * $p<0.05$. Rates for 2020 are shown but were excluded from model fitting. Data are from U.S. Cancer Statistics.

**Supplemental Figure 2: Trends in HPV-associated OPSCC incidence among females by stage at diagnosis and Appalachian status, 2005–2022.**

Points show observed annual age-adjusted rates per 100,000 (2000 US standard population), and lines show Joinpoint-fitted trends. Labels give APCs (%); * $p<0.05$. Rates for 2020 are shown but were excluded from model fitting. Data are from U.S. Cancer Statistics.
