## Supplementary figures and images for "Disparities in Oropharyngeal Squamous Cell Carcinoma Incidence and Mortality Trends by Sex and Appalachian Status"

### Supplemental Figure 1

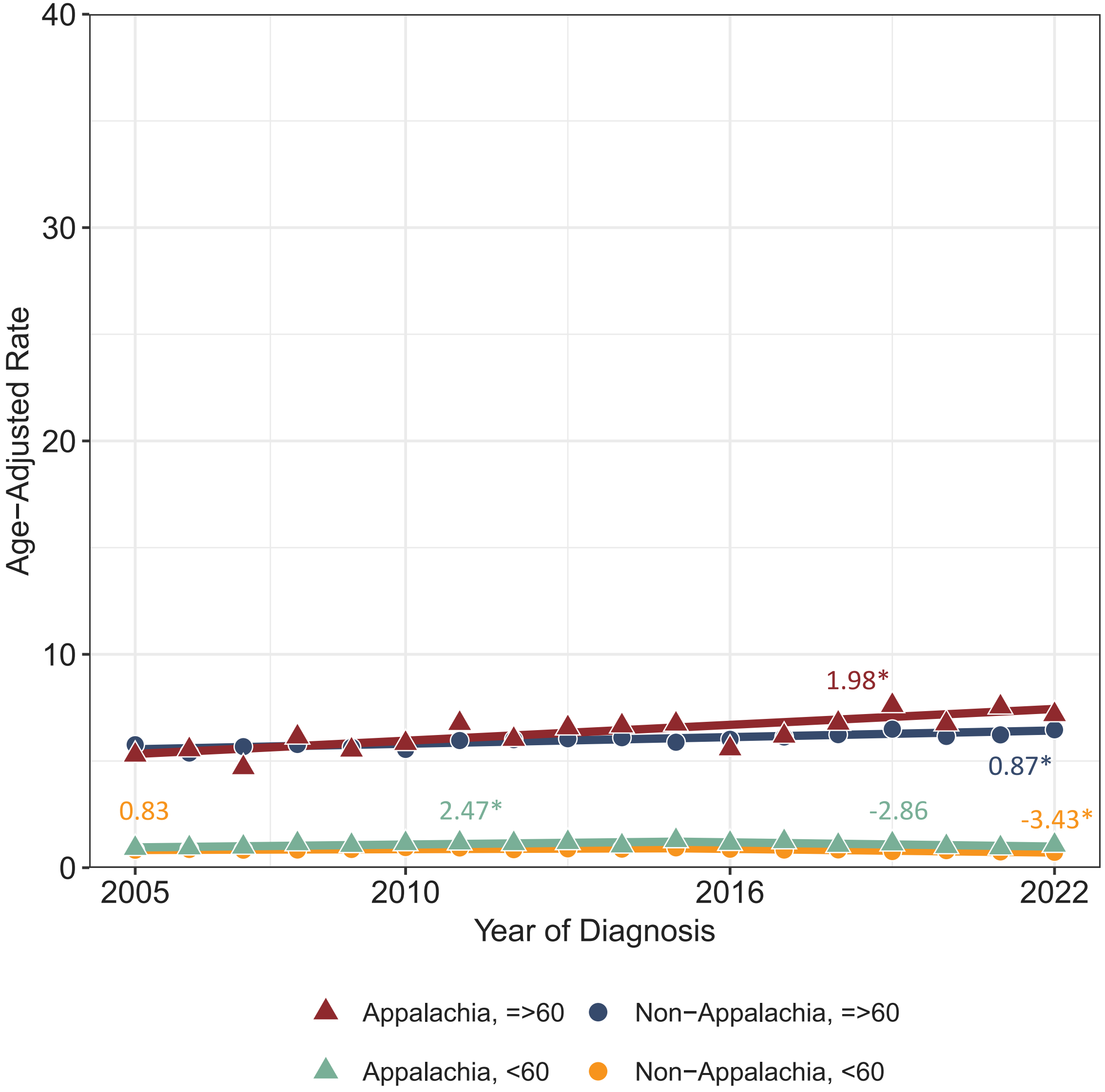

Age−Adjusted Rate
40
30
20
10
0
1.98*
0.87*
0.83
2.47*
-2.86
-3.43*
2005
2010
2016
2022
Year of Diagnosis
Appalachia, =>60
Non−Appalachia, =>60
Appalachia, <60
Non−Appalachia, <60

### Supplemental Figure 2

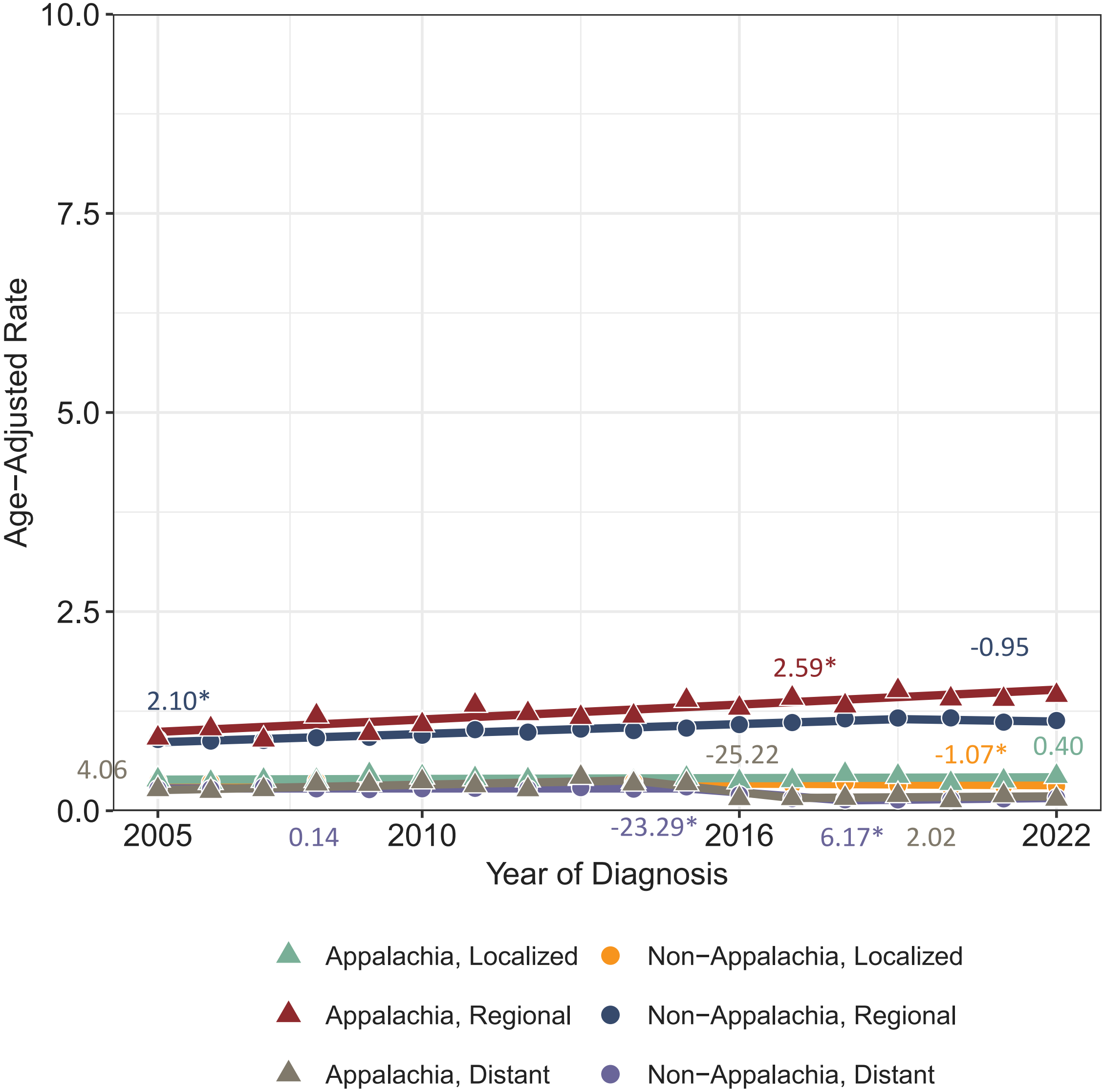

Age−Adjusted Rate
10.0
7.5
5.0
2.5
0.0
2.10*
2.59*
-0.95
4.06
-25.22
-1.07*
0.40
2005
0.14
2010
-23.29*
2016
6.17*
2.02
2022
Year of Diagnosis
Appalachia, Localized
Non−Appalachia, Localized
Appalachia, Regional
Non−Appalachia, Regional
Appalachia, Distant
Non−Appalachia, Distant
